# Glucose and Insulin-Related Traits, Type 2 Diabetes and Risk of Osteoporosis: A Mendelian Randomization Study

**DOI:** 10.64898/2026.11.30.26369258

**Authors:** Jingzhe Yu, Kaijun Sun, Zhaoqian He, Bo Wu

**Affiliations:** China-Japan Union Hospital of Jilin University, Changchun, China; The First Hospital of Jilin University; Department of Liver Surgery, State Key Laboratory of Oncology in South China, Guangdong Provincial Clinical Research Center for Cancer, Sun Yat-sen University Cancer Center, Guangzhou, China; Department of Orthopaedics, The First Hospital of Jilin University, No.71, Street Xinmin Road, Chaoyang District, Changchun, Jilin, China

## Abstract

**Background:** In observational studies, the link between osteoporosis (OP) and diabetes mellitus is well established. However, the causality of the association has not been established yet. The present study aims to clarify the causal relationship between Type 2 Diabetes (T2D) and OP via a Mendelian randomization (MR) approach.

**Methods:** Genome-wide association study (GWAS) summary statistics were obtained for T2D, glycated hemoglobin (HbA1c), fasting glucose (FG), fasting insulin (FI) and 2 h glucose after an oral glucose challenge (2hGlu) as exposures. Bone mineral density (BMD) statistics including total body BMD, femoral neck BMD, lumbar spine BMD, forearm BMD, and heel BMD were used as phenotypes for OP. Three different methods (inverse variance weighted [IVW], weight median, and MR-Egger) were used to calculate causal estimates using a two-sample MR framework. Heterogeneity and horizontal pleiotropy were assessed using Cochran Q test, MR-Egger regression intercept and MR-Pleiotropy RESidual Sum and Outlier (MR-PRESSO), respectively.

**Results:** Genetic predisposition to T2D were positively associated with total body BMD in Europeans (IVW: OR: 1.04, 95% CI 1.02 to 1.06, P = 1.10×10^-5^) and East Asians (IVW: OR: 1.05, 95% CI 1.04 to 1.07, P = 2.79×10^-11^) and trans-ancestry groups (IVW: OR: 1.07, 95% CI 1.05 to 1.09, P = 1.54×10^-9^). Similar association was also noted between genetic predisposition to T2D (IVW: OR: 1.02, 95% CI 1.01 to 1.03, P = 2.68×10^-4^) and heel BMD in East Asians. Genetic predisposition to FI were positively associated with total body BMD (IVW: OR: 1.29, 95% CI 1.14 to 1.45, P = 3.51×10^-5^) and lumbar spine BMD (IVW: OR: 1.50, 95% CI 1.22 to 1.83, P = 1.02×10^-4^) and heel BMD (IVW: OR: 1.26, 95% CI 1.17 to 1.37, P = 9.36×10^-9^) in Europeans respectively. Nonsignificant effects on the risk of OP were observed with HbA1c levels and FG levels and 2hGlu levels across different populations.

**Conclusion:** These findings provide evidence supporting associations of genetically predicted T2D and FI with OP risk.

## 1. Introduction

OP is a metabolic bone disease characterized by decreased bone mineral density (BMD) and destruction of the microstructure of bone tissue, leading to increased bone fragility and susceptibility to fractures^1^. Patients with mild OP have no obvious symptoms, and as the disease progresses, they may develop low back pain or even generalized bone pain. There are several ways to measure bone density, and dual-energy X-ray absorptiometry (DXA) is a clinical standard for predicting fracture risk in the general population ^2^. The forearm BMD (FA-BMD), femoral neck BMD (FN-BMD), and lumbar spine BMD (LS-BMD) are the most commonly measurements used for diagnosing OP^3^. Recently, the total body BMD (TB-BMD) and heel BMD (eBMD) have also been used to estimate OP^4^. Approximately 50% of women and 20% of men are expected to have an osteoporotic fracture in their lifetime ^5^.Fractures lead to increased morbidity, excessive mortality, decline in physical and cognitive functioning, decreased life quality and loss of autonomy ^6^. One study suggests that by 2040, the percentage of the Chinese population over the age of 50 will increase by 100% roughly, and the number of fragility fractures in China will grow at an annual rate of 135 % ^7^. These evidence shows that OP and its complications impose a heavy social and economic burden on society, and the World Health Organization (WHO) has identified OP as a major public health problem ^8^.

T2D is a chronic metabolic disease that most often has an onset after the age of 35 to 40. According to the WHO, the burden of diabetes is increasing, affecting 422 million people worldwide^9^. Patients are characteristically hyperglycemic, relatively insulin deficient, and insulin resistant, and complications include cardiovascular disease, neuropathy, nephropathy, retinopathy, and^10^. According to a recent meta-analysis, increase in fracture risk is a well-recognized complication of T2D, with a 33% increase in hip fracture and a 19% increase in the risk of nonvertebral fracture, compared with patients without diabetes mellitus ^11^. Alterations in bone microarchitecture and material strength properties may lead to reduced resistance to loads and stresses and thus susceptibility to fracture ^2^. Currently, the research findings regarding the relationship between T2D and OP are inconsistent. Some studies have found individuals with T2D have higher BMD compared to those without the disease^12^. While others report there is a correlation between high blood glucose levels and reduced BMD^13^. Though elevated FG levels have been associated with OP in observational studies, whether these associations are causal remains unclear. This may be explained by differences in study populations, differences in study design, and other potential factors.

MR uses genetic variation as an instrumental variable (IVs) to study the relationship between genetically predicted risk factors and outcomes ^14^.Exposure-associated genetic variants identified in large-scale GWAS are used as IVs in MR studies ^15^. Given the random assignment of genetic variation at conception, MR is less susceptible to confounding than observational studies, presenting unbiased results independent of measured and unmeasured confounders ^16^.Utilizing independently and stochastically inherited genetic variation allows MR to identify confounding better than phenotypic observational studies, thus strengthening causal inference ^17^.

In this study, a MR approach was used to explore the causality between T2D and glucose and insulin-related traits (FG, FI, 2hGLu, HbA1c) and OP phenotypes including TB-BMD, FA-BMD, FN-BMD, LS-BMD and eBMD across different populations.

## 2. Method

### Study design

The present two-sample MR study was conducted using summary data from published studies to assess the causality between T2D/FG/FI/2hGLu/HbA1c and TB-BMD/FA-BMD/FN-BMD/LS-BMD/eBMD^18,19^. MR analyses were based on three key assumptions: (1) genetic variation must be significantly associated with exposures; (2) genetic variation is not associated with potential confounders between exposures and outcomes; (3) genetic variation is not directly related to outcomes, but can only be causally related to it through exposures ^20,21^.

### T2D and Glucose and Insulin-Related Traits and BMD GWAS summary statistics

Summary statistics of T2D was obtained from the DIAGRAM (Diabetes Genetics Replication and Meta-Analysis) Consortium, which provides European ancestry (EUR), East Asian ancestry (EAS), South Asian ancestry (SAS), and trans-ancestry (TA) GWAS. The DIAGRAM Consortium was the largest meta-analysis to date of the T2D GWAS studies including 180,834 cases and 1,159,055 controls ^22^. GWAS data for glucose and insulin-related traits (FG, FI, 2hGLu, HbA1c) were obtained from the MAGIC (Meta-Analyses of Glucose and Insulin-Related Traits Consortium) data sets of European ancestry and East Asian ancestry and South Asian ancestry and Hispanic ancestry (HISP) and African-American ancestry (AA) and TA^23^.

GWAS summary statistics for FN-BMD (n = 32,735), LS-BMD (n = 33,297) and FA-BMD (n = 8143) were downloaded from GEnetic Factors for Osteoporosis (GEFOS) Consortium (http://www.gefos.org/)^24^. Summary statistics of TB-BMD were obtained from the meta-analysis of TB-BMD GWASs including 66,628 individuals^25^. The GWAS data for eBMD is from the GWAS Data released by UKbiobank (UKBB)^26^.

### IV selection

From the GWAS summary statistics for T2D and Glucose and Insulin-Related Traits, we performed a series of quality control steps to select eligible single nucleotide polymorphisms (SNPs). First, we extracted SNPs reaching genome-wide significance (P < 5 × 10^-8^). Then we performed the linkage disequilibrium (LD) clumping function (R2 < 0.001, window size = 10,000 kb) to select the independent SNPs. The 1000 Genomes Project Phase 3 datasets were used to calculate LD between the variants^27^. Besides, we calculated the F-statistic of SNPs to assess the strength of IVs, and if F-statistic is greater than 10, it implies that the likelihood of weak instrumental variable bias is very low^28^.

### MR estimates

In this study, we used several reliable MR methods, including IVW, weighted median (WM) and MR-Egger regression. The IVW method is used as the primary method in this analysis. The IVW method combines the Wald estimates (the β coefficient of the outcome SNP divided by the β coefficient of the exposure SNP) of each SNP using meta-analysis to obtain an overall estimation of the impact of exposures on outcomes. If significant heterogeneity is observed (P < 0.05), a random-effects IVW model is employed^29^. WM and MR-Egger are methods used to test the consistency of MR results, and detect/correct horizontal pleiotropy. WM allows for the inclusion of invalid SNPs, and it uses more than half of the valid SNPs for causal estimation ^30^. In MR-Egger regression, all SNPs are allowed to have pleiotropic effects. It can detect horizontal pleiotropy through an intercept test and provide estimates after correcting for pleiotropy. However, MR-Egger regression has lower power compared to other methods. Sensitivity analysis using MR-Egger regression and MR-PRESSO analysis evaluates the potential pleiotropic effects of SNPs used as IVs ^31–33^.

Heterogeneity is quantified using Cochran’s Q statistic, with a significance level of P < 0.05 indicating the presence of heterogeneity^34,35^. In addition, the “leave-one-out” method was performed to identify potential driver SNPs^36^. We also used forest plot and scatter plot to visualize the heterogeneity of the SNP estimates used and to determine whether associations were driven by certain SNPs. To handle multiple testing, the Bonferroni correction (0.05/160, P < 3.13 × 10^-4^) method was used. The association between the exposure and the outcome phenotype is considered significant if it is less than 3.13 × 10^-4^. Suggestive association results were those significant (P < 0.05) before, but not after Bonferroni correction (P < 3.13 × 10^-4^). All statistical analyses were conducted using R (version 4.0.3). The IVW, weighted median, and MR-Egger regression methods were performed using the “TwoSampleMR” package (version 0.5.4). The MR-PRESSO test was carried out using the “MRPRESSO” package.

## 3. Results

In the primary analysis, the number of SNPs used for each ancestry of T2D/FG/FI/2hGLu/HbA1c (AA, EAS, EUR, HISP, SAS and TA) varied from 10 to 239, which were selected to estimate the effect of T2D/FG/FI/2hGLu/HbA1c on OP through BMD statistics (TB-BMD, FA-BMD, FN-BMD, LS-BMD, eBMD) (Supplementary Table 1). Moreover, all F-statistics > 10 indicated no weak instrument bias.

### Effects of T2D on OP

The MR analysis presented in Figure 1 and Table 1, indicated that T2D demonstrated a significant association with a decreased risk of OP. We identified significant MR association between genetically predicted T2D and TB-BMD in EAS, EUR and TA respectively using IVW method (EAS: OR = 1.05, P = 2.79×10^-11^; EUR: OR = 1.04, P = 1.10×10^-5^; TA: OR = 1.07, P = 1.54×10^-19^), which passed the Bonferroni correction. Notably, genetically predicted T2D in meta-analysis of EAS, EUR, SAS and TA GWASs also has been demonstrated to have a significant causal relationship with TB-BMD (OR = 1.04, P < 1.00×10^-4^). Furthermore, according to IVW method, there is a significant causal connection between genetically predicted T2D and FN-BMD (OR = 1.02, P = 1.00×10^-4^) in meta-analysis of EAS, EUR, SAS and TA GWASs. It’s interesting to note that genetically predicted T2D in EAS, EUR and TA showed a suggestive MR association with FN-BMD respectively using IVW method (EAS: OR = 1.03, P = 0.01; EUR: OR = 1.03, P = 0.03; TA: OR = 1.03, P = 0.02). There was also a suggestive causal association between genetically predicted T2D and FA-BMD in meta-analysis of EAS, EUR, SAS and TA GWASs (IVW: OR = 1.04, P =3.20×10^-3^). Additionally, genetically predicted T2D in meta-analysis of EAS, EUR, SAS and TA GWASs has a significant association with an increased LS-BMD under the IVW model (OR 1.03, P <1.00×10^-4^). T2D in EUR, SAS and TA exhibited a suggestive correlation with LS-BMD respectively using IVW method (EUR: OR = 1.04, P = 0.01; SAS: OR = 1.04, P = 0.01; TA: OR = 1.05, P = 2.46×10^-3^). Meanwhile, genetically predicted T2D in EAS and meta-analysis of EAS, EUR, SAS and TA GWASs was significantly linked to an increased eBMD using IVW method (EAS: OR = 1.02, P = 2.68×10^-4^; Meta: OR = 1.02, P < 1.00×10^-4^). T2D in EUR and TA presented a suggestive MR correlation with eBMD under the IVW model (EUR: OR = 1.02, P = 1.99×10^-3^; TA: OR = 1.02, P = 5.96×10^-3^).

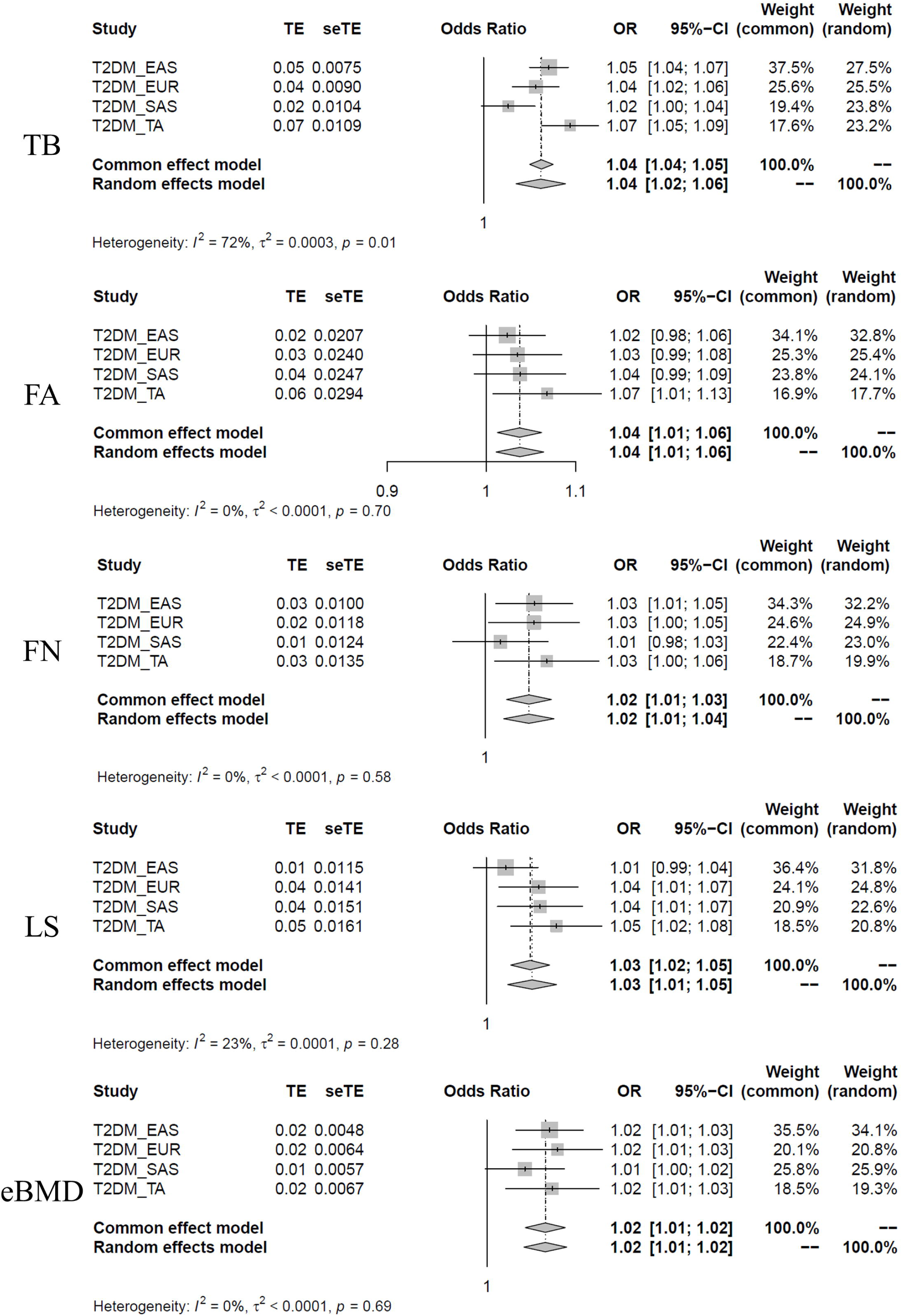

**Table 1.** The result of MR estimates using IVW method (T2DM on BMD).

| exposure | outcome | Ancestry | No.of SNPs | OR | 95%LCI | 95%UCI | P_values | Bonferri |
|---|---|---|---|---|---|---|---|---|
| T2DM | TB-BMD | EAS | 107 | 1.050972 | 1.0357 | 1.066468 | 2.79E-11 | 3.13E-04 |
|  |  | EUR | 193 | 1.040524 | 1.022261 | 1.059114 | 0.000011 | 3.13E-04 |
|  |  | SAS | 38 | 1.018966 | 0.998438 | 1.039917 | 0.070386 | 3.13E-04 |
|  |  | TA | 239 | 1.068061 | 1.045481 | 1.091129 | 1.54E-09 | 3.13E-04 |
|  |  | Meta |  | 1.0445 | 1.025 | 1.0644 | < 0.0001 | 3.13E-04 |
| T2DM | FA-BMD | EAS | 111 | 1.022637 | 0.982058 | 1.064892 | 0.278553 | 3.13E-04 |
|  |  | EUR | 207 | 1.033838 | 0.986358 | 1.083603 | 0.165335 | 3.13E-04 |
|  |  | SAS | 44 | 1.036705 | 0.987645 | 1.088201 | 0.145015 | 3.13E-04 |
|  |  | TA | 224 | 1.066923 | 1.007233 | 1.130151 | 0.027429 | 3.13E-04 |
|  |  | Meta |  | 1.0362 | 1.012 | 1.061 | 0.0032 | 3.13E-04 |
| T2DM | FN-BMD | EAS | 109 | 1.025406 | 1.005518 | 1.045686 | 0.012048 | 3.13E-04 |
|  |  | EUR | 195 | 1.025215 | 1.001766 | 1.049212 | 0.034902 | 3.13E-04 |
|  |  | SAS | 40 | 1.007787 | 0.983641 | 1.032526 | 0.530709 | 3.13E-04 |
|  |  | TA | 209 | 1.031865 | 1.004862 | 1.059595 | 0.020424 | 3.13E-04 |
|  |  | Meta |  | 1.0226 | 1.0109 | 1.0344 | 0.0001 | 3.13E-04 |
| T2DM | LS-BMD | EAS | 102 | 1.013504 | 0.990978 | 1.036541 | 0.242128 | 3.13E-04 |
|  |  | EUR | 192 | 1.036915 | 1.008676 | 1.065945 | 0.010077 | 3.13E-04 |
|  |  | SAS | 40 | 1.03809 | 1.007775 | 1.069316 | 0.013427 | 3.13E-04 |
|  |  | TA | 206 | 1.049869 | 1.017322 | 1.083458 | 0.002455 | 3.13E-04 |
|  |  | Meta |  | 1.0309 | 1.0171 | 1.045 | < 0.0001 | 3.13E-04 |
| T2DM | eBMD | EAS | 105 | 1.017761 | 1.008169 | 1.027444 | 0.000268 | 3.13E-04 |
|  |  | EUR | 174 | 1.020027 | 1.007285 | 1.03293 | 0.00199 | 3.13E-04 |
|  |  | SAS | 36 | 1.010724 | 0.999566 | 1.022008 | 0.05966 | 3.13E-04 |
|  |  | TA | 214 | 1.018549 | 1.005294 | 1.03198 | 0.005958 | 3.13E-04 |
|  |  | Meta |  | 1.0165 | 1.0108 | 1.0223 | < 0.0001 | 3.13E-04 |

The sensitivity analysis revealed no evidence of horizontal pleiotropy (P > 0.05) in significant MR associations (Supplementary Table 4). However, significant heterogeneity was observed between T2D in TA and TB-BMD referring to the Cochran Q test (Q_value < 0.05) (Supplementary Table 2). And significant heterogeneity was also observed between T2D in EAS and eBMD (Q_value < 0.05) (Supplementary Table 2). Moreover, Leave-one-out studies were used for further sensitivity analysis, which showed that our conclusions were credible because no single SNP was likely to have affected the causal connection (Supplementary Figure 1).

### Effects of 2hGLu on OP

By estimating the causative influence of 2hGLu on the risk of OP, the MR analysis included in the Figure 2 and Table 2 showed that there was no significant correlation between 2hGLu and the risk of OP in IVW method. We found genetically predicted 2hGLu in TA was suggestively associated with a decrease TB-BMD (IVW: OR = 0.998, P = 0.03). The results of the Cochran’s Q, MR-PRESSO, and MR-Egger tests (P > 0.05) did not provide any indication of heterogeneity or pleiotropy of the genetic instrumental markers, indicating that the IVW regression provides objective estimates for the causal effect.

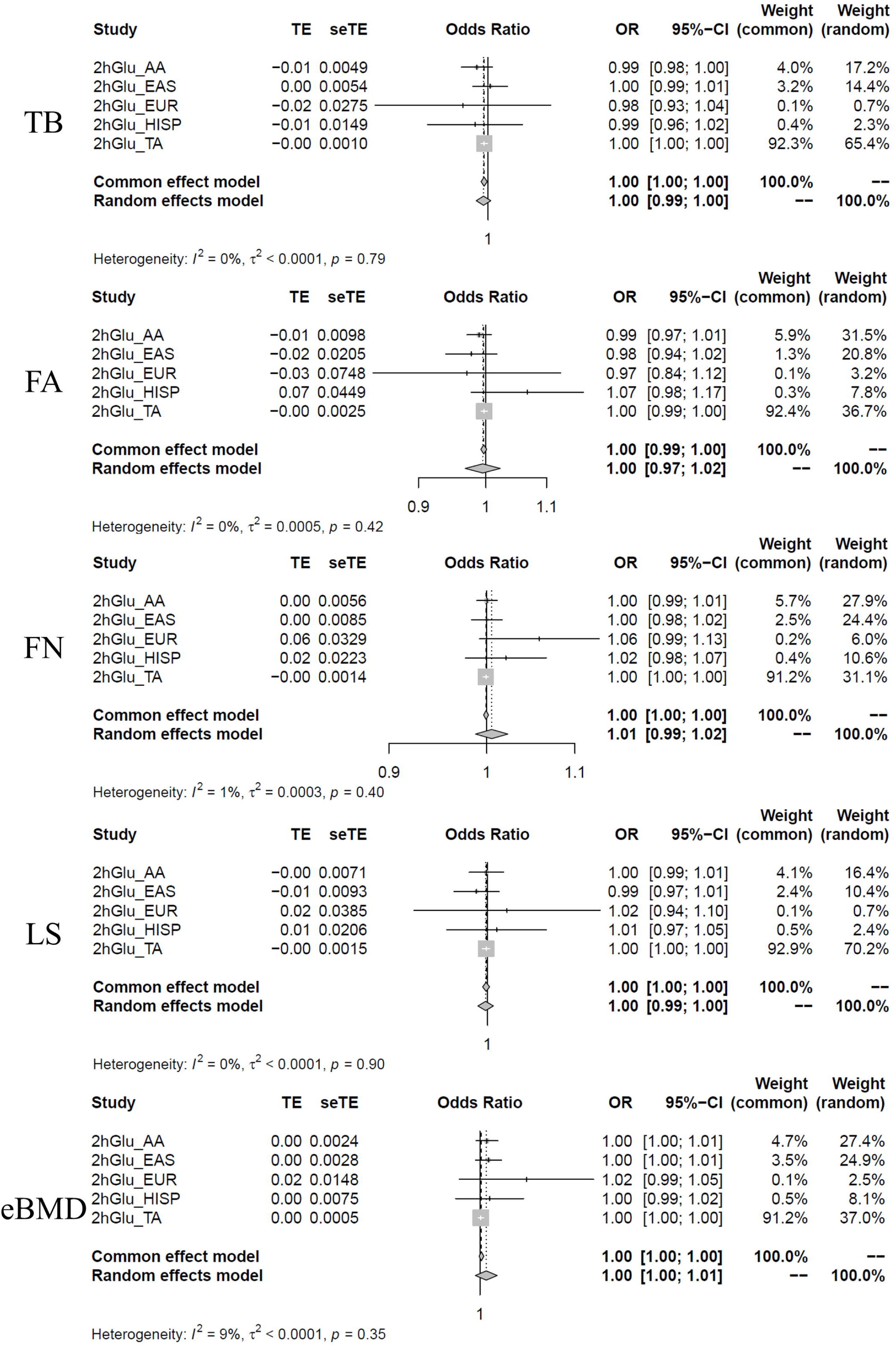

**Table 2.** The result of MR estimates using IVW method (2hGlu on BMD).

| exposure | outcome | Ancestry | No.of SNPs | OR | 95%LCI | 95%UCI | P_values | Bonferri |
|---|---|---|---|---|---|---|---|---|
| 2hGlu | TB-BMD | AA | 15 | 0.993222 | 0.983819 | 1.002716 | 0.161156 | 3.13E-04 |
|  |  | EAS | 11 | 1.001364 | 0.99075 | 1.012091 | 0.802073 | 3.13E-04 |
|  |  | EUR | 22 | 0.984704 | 0.933028 | 1.039243 | 0.575183 | 3.13E-04 |
|  |  | HISP | 11 | 0.992128 | 0.963577 | 1.021526 | 0.595795 | 3.13E-04 |
|  |  | TA | 13 | 0.997752 | 0.99578 | 0.999729 | 0.025832 | 3.13E-04 |
|  |  | Meta |  | 0.9976 | 0.9958 | 0.9995 | 0.0151 | 3.13E-04 |
| 2hGlu | FA-BMD | AA | 18 | 0.989805 | 0.971058 | 1.008915 | 0.293585 | 3.13E-04 |
|  |  | EAS | 10 | 0.977665 | 0.939166 | 1.017743 | 0.270474 | 3.13E-04 |
|  |  | EUR | 29 | 0.97078 | 0.838381 | 1.124087 | 0.691802 | 3.13E-04 |
|  |  | HISP | 14 | 1.06721 | 0.977315 | 1.165373 | 0.147369 | 3.13E-04 |
|  |  | TA | 11 | 0.997468 | 0.992667 | 1.002292 | 0.303007 | 3.13E-04 |
|  |  | Meta |  | 0.9969 | 0.9923 | 1.0015 | 0.1908 | 3.13E-04 |
| 2hGlu | FN-BMD | AA | 18 | 1.00033 | 0.98934 | 1.011441 | 0.95336 | 3.13E-04 |
|  |  | EAS | 10 | 1.000213 | 0.983726 | 1.016977 | 0.979957 | 3.13E-04 |
|  |  | EUR | 28 | 1.058559 | 0.99245 | 1.12907 | 0.083691 | 3.13E-04 |
|  |  | HISP | 14 | 1.020914 | 0.977217 | 1.066565 | 0.353714 | 3.13E-04 |
|  |  | TA | 11 | 0.999114 | 0.996354 | 1.001882 | 0.530061 | 3.13E-04 |
|  |  | Meta |  | 0.9994 | 0.9967 | 1.002 | 0.6492 | 3.13E-04 |
| 2hGlu | LS-BMD | AA | 18 | 0.999101 | 0.98527 | 1.013126 | 0.899344 | 3.13E-04 |
|  |  | EAS | 10 | 0.991188 | 0.973221 | 1.009487 | 0.342958 | 3.13E-04 |
|  |  | EUR | 26 | 1.016015 | 0.942188 | 1.095627 | 0.679752 | 3.13E-04 |
|  |  | HISP | 14 | 1.007468 | 0.9676 | 1.048979 | 0.717964 | 3.13E-04 |
|  |  | TA | 11 | 0.999067 | 0.996153 | 1.001989 | 0.530859 | 3.13E-04 |
|  |  | Meta |  | 0.9989 | 0.9961 | 1.0018 | 0.4623 | 3.13E-04 |
| 2hGlu | eBMD | AA | 19 | 1.003037 | 0.99831 | 1.007786 | 0.2083 | 3.13E-04 |
|  |  | EAS | 11 | 1.003728 | 0.998196 | 1.009291 | 0.186989 | 3.13E-04 |
|  |  | EUR | 19 | 1.020403 | 0.991156 | 1.050513 | 0.173432 | 3.13E-04 |
|  |  | HISP | 14 | 1.004217 | 0.98953 | 1.019122 | 0.575583 | 3.13E-04 |
|  |  | TA | 13 | 1.000358 | 0.999281 | 1.001437 | 0.514647 | 3.13E-04 |
|  |  | Meta |  | 1.0006 | 0.9996 | 1.0017 | 0.219 | 3.13E-04 |

### Effects of FG on OP

There was no significant association between FG and the risk of OP in MR analysis (Figure 3 and Table 3). By applying the IVW approach, there was a suggestive causal relationship between FG and eBMD (HISP: OR = 1.06, P = 0.01; SAS: OR = 1.01, P = 0.01) (Table 3). In sensitivity analyses, there was no heterogeneity and horizontal pleiotropy among the selected IVs for FG in AA, EAS, EUR, HISP, SAS and TA (Supplementary Tables 2,4).

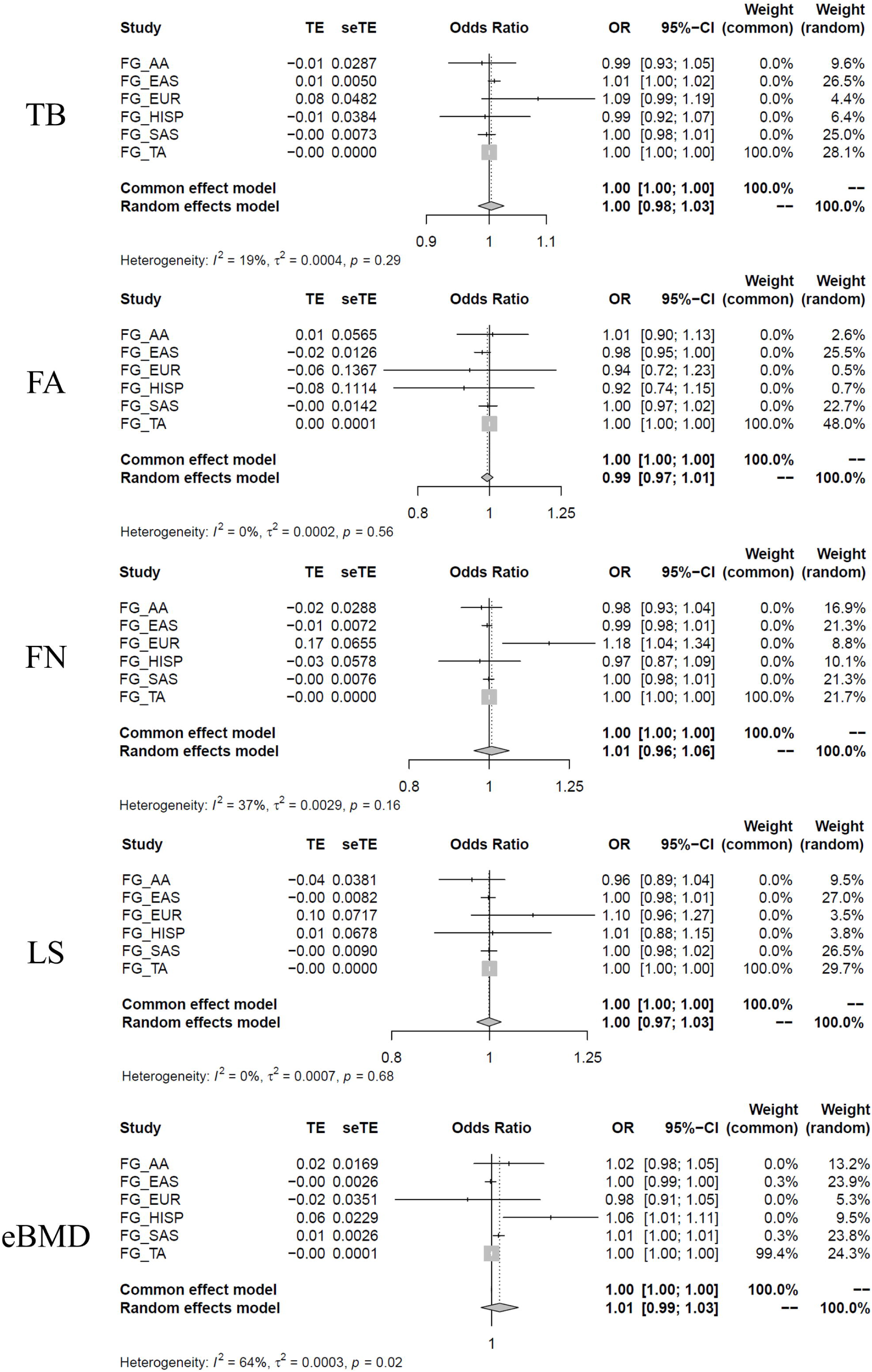

**Table 3.** The result of MR estimates using IVW method (FG on BMD).

| exposure | outcome | Ancestry | No.of SNPs | OR | 95%LCI | 95%UCI | P_values | Bonferri |
|---|---|---|---|---|---|---|---|---|
| FG | TB-BMD | AA | 26 | 0.988254 | 0.934106 | 1.04554 | 0.681077 | 3.13E-04 |
|  |  | EAS | 36 | 1.008322 | 0.998483 | 1.018258 | 0.097611 | 3.13E-04 |
|  |  | EUR | 72 | 1.085307 | 0.987505 | 1.192795 | 0.089312 | 3.13E-04 |
|  |  | HISP | 16 | 0.993061 | 0.92103 | 1.070725 | 0.856169 | 3.13E-04 |
|  |  | SAS | 29 | 0.995705 | 0.98152 | 1.010096 | 0.556581 | 3.13E-04 |
|  |  | TA | 37 | 0.999969 | 0.999927 | 1.000012 | 0.161519 | 3.13E-04 |
|  |  | Meta |  | 1 | 0.9999 | 1 | 0.1633 | 3.13E-04 |
| FG | FA-BMD | AA | 27 | 1.010225 | 0.90438 | 1.128458 | 0.857028 | 3.13E-04 |
|  |  | EAS | 35 | 0.978204 | 0.954311 | 1.002695 | 0.080692 | 3.13E-04 |
|  |  | EUR | 62 | 0.940741 | 0.719693 | 1.22968 | 0.654857 | 3.13E-04 |
|  |  | HISP | 21 | 0.923208 | 0.742098 | 1.148517 | 0.473282 | 3.13E-04 |
|  |  | SAS | 26 | 0.995808 | 0.968511 | 1.023875 | 0.767071 | 3.13E-04 |
|  |  | TA | 32 | 1.000075 | 0.99995 | 1.000199 | 0.239453 | 3.13E-04 |
|  |  | Meta |  | 1.0001 | 0.9999 | 1.0002 | 0.2437 | 3.13E-04 |
| FG | FN-BMD | AA | 27 | 0.978927 | 0.925112 | 1.035871 | 0.460323 | 3.13E-04 |
|  |  | EAS | 33 | 0.993883 | 0.980042 | 1.007919 | 0.391116 | 3.13E-04 |
|  |  | EUR | 61 | 1.181014 | 1.038718 | 1.342803 | 0.011087 | 3.13E-04 |
|  |  | HISP | 19 | 0.973493 | 0.869141 | 1.090372 | 0.642362 | 3.13E-04 |
|  |  | SAS | 25 | 0.998221 | 0.983502 | 1.01316 | 0.814257 | 3.13E-04 |
|  |  | TA | 32 | 0.999975 | 0.999925 | 1.000025 | 0.331641 | 3.13E-04 |
|  |  | Meta |  | 1 | 0.9999 | 1 | 0.3298 | 3.13E-04 |
| FG | LS-BMD | AA | 27 | 0.960959 | 0.891764 | 1.035523 | 0.296259 | 3.13E-04 |
|  |  | EAS | 30 | 0.997135 | 0.981307 | 1.013219 | 0.725294 | 3.13E-04 |
|  |  | EUR | 61 | 1.103733 | 0.959086 | 1.270196 | 0.168473 | 3.13E-04 |
|  |  | HISP | 19 | 1.007433 | 0.882141 | 1.15052 | 0.912976 | 3.13E-04 |
|  |  | SAS | 25 | 0.998602 | 0.981161 | 1.016354 | 0.876374 | 3.13E-04 |
|  |  | TA | 32 | 0.999971 | 0.999913 | 1.00003 | 0.336769 | 3.13E-04 |
|  |  | Meta |  | 1 | 0.9999 | 1 | 0.3358 | 3.13E-04 |
| FG | eBMD | AA | 19 | 1.016503 | 0.983355 | 1.050768 | 0.3332 | 3.13E-04 |
|  |  | EAS | 34 | 0.999084 | 0.994083 | 1.004109 | 0.720272 | 3.13E-04 |
|  |  | EUR | 62 | 0.977494 | 0.912578 | 1.047028 | 0.516178 | 3.13E-04 |
|  |  | HISP | 15 | 1.057527 | 1.011022 | 1.106172 | 0.01478 | 3.13E-04 |
|  |  | SAS | 28 | 1.006644 | 1.001438 | 1.011878 | 0.012316 | 3.13E-04 |
|  |  | TA | 31 | 0.999882 | 0.999602 | 1.000162 | 0.407883 | 3.13E-04 |
|  |  | Meta |  | 1.0076 | 0.9899 | 1.0257 | 0.4012 | 3.13E-04 |

### Effects of FI on OP

The MR analysis revealed significant correlation between FI and the risk of OP (Figure 4 and Table 4). According to the IVW method, the significant causal effects of FI in EUR on the TB-BMD, LS-BMD and eBMD were established (TB-BMD: OR = 1.29, P = 3.51×10^-5^; LS-BMD: OR = 1.50, P = 1.02×10^-4^; eBMD: OR = 1.26, P = 9.36×10^-9^). Meanwhile, genetically predicted FI in TA may suggestively raise TB-BMD and FN-BMD (TB-BMD: OR = 0.998, P = 7.94×10^-4^; FN-BMD: OR =0.998, P = 0.02). Furthermore, genetically predicted FI in HISP was found to be suggestively linked to increased LS-BMD (IVW: OR = 1.15, P = 4.84×10^-3^). Utilizing the IVW approach, there was also a suggestive correlation between FI in EUR and FA-BMD (OR = 1.65, P = 3.71×10^-3^).

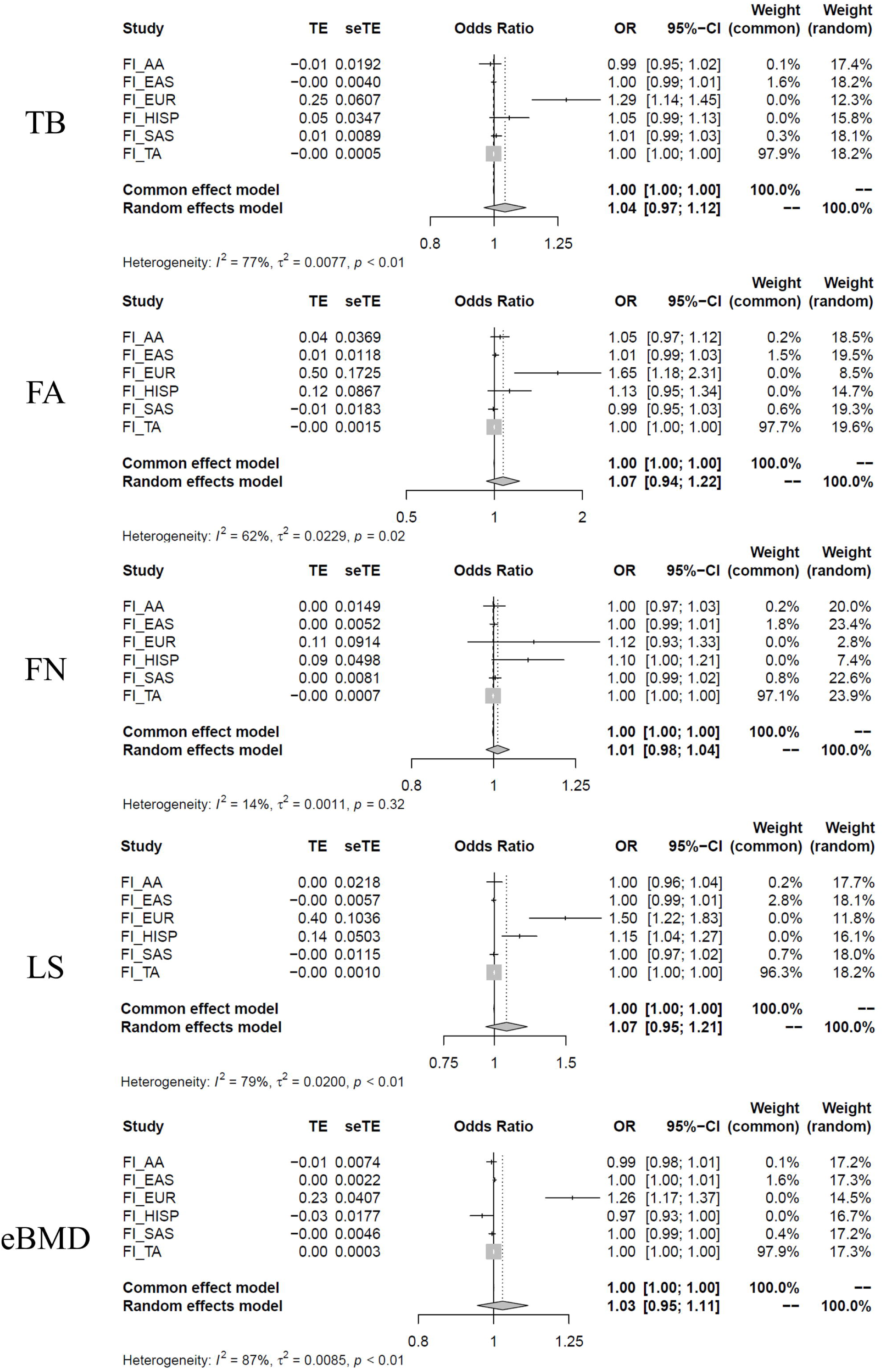

**Table 4.** The result of MR estimates using IVW method (FI on BMD).

| exposure | outcome | Ancestry | No.of SNPs | OR | 95%LCI | 95%UCI | P_values | Bonferri |
|---|---|---|---|---|---|---|---|---|
| FI | TB-BMD | AA | 19 | 0.98682 | 0.950421 | 1.024612 | 0.488955 | 3.13E-04 |
|  |  | EAS | 28 | 0.998937 | 0.991131 | 1.006805 | 0.790485 | 3.13E-04 |
|  |  | EUR | 72 | 1.285513 | 1.141317 | 1.447928 | 3.51E-05 | 3.13E-04 |
|  |  | HISP | 20 | 1.054659 | 0.985258 | 1.128949 | 0.125436 | 3.13E-04 |
|  |  | SAS | 23 | 1.007758 | 0.990313 | 1.02551 | 0.385717 | 3.13E-04 |
|  |  | TA | 29 | 0.99826 | 0.997245 | 0.999276 | 0.000794 | 3.13E-04 |
|  |  | Meta |  | 1.0387 | 0.9651 | 1.1179 | 0.3113 | 3.13E-04 |
| FI | FA-BMD | AA | 20 | 1.045463 | 0.972586 | 1.123801 | 0.227815 | 3.13E-04 |
|  |  | EAS | 29 | 1.009436 | 0.986445 | 1.032963 | 0.424312 | 3.13E-04 |
|  |  | EUR | 69 | 1.649686 | 1.176439 | 2.313309 | 0.003708 | 3.13E-04 |
|  |  | HISP | 22 | 1.127549 | 0.951373 | 1.336351 | 0.166079 | 3.13E-04 |
|  |  | SAS | 24 | 0.9896 | 0.954702 | 1.025773 | 0.568163 | 3.13E-04 |
|  |  | TA | 25 | 0.998209 | 0.995357 | 1.001068 | 0.219307 | 3.13E-04 |
|  |  | Meta |  | 1.0703 | 0.9388 | 1.2202 | 0.3099 | 3.13E-04 |
| FI | FN-BMD | AA | 20 | 1.001822 | 0.97308 | 1.031413 | 0.902464 | 3.13E-04 |
|  |  | EAS | 28 | 1.000744 | 0.990603 | 1.010988 | 0.886245 | 3.13E-04 |
|  |  | EUR | 57 | 1.115196 | 0.932325 | 1.333935 | 0.232808 | 3.13E-04 |
|  |  | HISP | 21 | 1.097803 | 0.995761 | 1.210301 | 0.06084 | 3.13E-04 |
|  |  | SAS | 24 | 1.004041 | 0.988243 | 1.020091 | 0.618204 | 3.13E-04 |
|  |  | TA | 25 | 0.998359 | 0.996961 | 0.99976 | 0.021691 | 3.13E-04 |
|  |  | Meta |  | 0.9985 | 0.9971 | 0.9999 | 0.0309 | 3.13E-04 |
| FI | LS-BMD | AA | 20 | 1.001134 | 0.959183 | 1.04492 | 0.958602 | 3.13E-04 |
|  |  | EAS | 28 | 0.996476 | 0.985469 | 1.007607 | 0.533384 | 3.13E-04 |
|  |  | EUR | 61 | 1.495682 | 1.220872 | 1.832348 | 0.000102 | 3.13E-04 |
|  |  | HISP | 21 | 1.152345 | 1.044094 | 1.27182 | 0.004843 | 3.13E-04 |
|  |  | SAS | 24 | 0.997014 | 0.97486 | 1.019672 | 0.794231 | 3.13E-04 |
|  |  | TA | 25 | 0.998488 | 0.996598 | 1.000381 | 0.117395 | 3.13E-04 |
|  |  | Meta |  | 1.0716 | 0.9523 | 1.2058 | 0.2507 | 3.13E-04 |
| FI | eBMD | AA | 15 | 0.993872 | 0.979656 | 1.008294 | 0.402975 | 3.13E-04 |
|  |  | EAS | 28 | 1.002658 | 0.998375 | 1.006958 | 0.224224 | 3.13E-04 |
|  |  | EUR | 59 | 1.263527 | 1.166565 | 1.368547 | 9.36E-09 | 3.13E-04 |
|  |  | HISP | 19 | 0.966036 | 0.933072 | 1.000165 | 0.051094 | 3.13E-04 |
|  |  | SAS | 23 | 0.995638 | 0.986774 | 1.004582 | 0.338 | 3.13E-04 |
|  |  | TA | 29 | 1.000209 | 0.999669 | 1.000748 | 0.448626 | 3.13E-04 |
|  |  | Meta |  | 1.0271 | 0.9526 | 1.1074 | 0.4862 | 3.13E-04 |

The results of the heterogeneity test showed that there was no significant heterogeneity among the chosen IVs (Q_value>0.05) (Supplementary Table 2). There was no horizontal pleiotropy, according to MR-Egger pleiotropy analyses or MR-PRESSO analyses (P-value > 0.05) (Supplementary Table 4). The robustness of the causal link between OP and FI was substantiated by leave-one-out analysis (Supplementary Figure 4).

### Effects of HbAC1 on OP

There was no significant relationship between HbAC1 and the risk of OP, according to the MR analysis (Figure 5 and Table 5). We observed a suggestive causal role of HbAC1 in EAS for FA-BMD (IVW: OR = 1.07, P = 0.02). Meanwhile, we observed no evidence that HbAC1 in AA, EUR, HISP, SAS and TA could influence the changes of TB-BMD, FN-BMD, LS-BMD, eBMD in 3 MR methods (Supplementary Table 3). The results showed no horizontal pleiotropy or heterogeneity (P-value > 0.05) (Supplementary Tables 2,4).

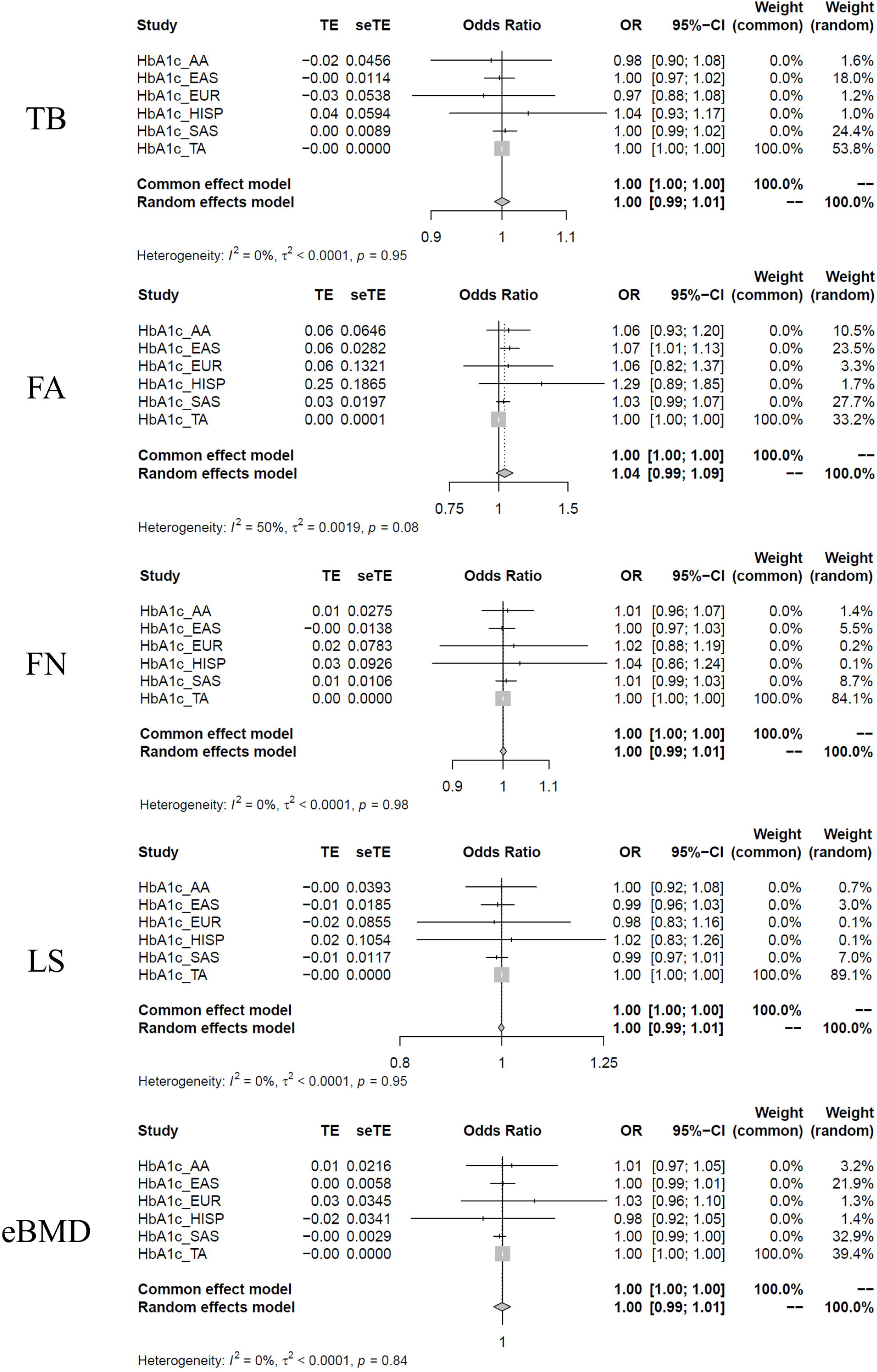

**Table 5.** The result of MR estimates using IVW method (HbA1c on BMD).

| exposure | outcome | Ancestry | No.of SNPs | OR | 95%LCI | 95%UCI | P_values | Bonferri |
|---|---|---|---|---|---|---|---|---|
| HbA1c | TB-BMD | AA | 11 | 0.983904 | 0.899778 | 1.075894 | 0.721953 | 3.13E-04 |
|  |  | EAS | 43 | 0.996345 | 0.974377 | 1.018808 | 0.747511 | 3.13E-04 |
|  |  | EUR | 118 | 0.973168 | 0.87577 | 1.0814 | 0.6132 | 3.13E-04 |
|  |  | HISP | 15 | 1.039419 | 0.925205 | 1.167733 | 0.515046 | 3.13E-04 |
|  |  | SAS | 74 | 1.004501 | 0.987206 | 1.022098 | 0.61231 | 3.13E-04 |
|  |  | TA | 66 | 0.999992 | 0.999927 | 1.000056 | 0.797186 | 3.13E-04 |
|  |  | Meta |  | 1 | 0.9999 | 1.0001 | 0.7978 | 3.13E-04 |
| HbA1c | FA-BMD | AA | 17 | 1.05989 | 0.933929 | 1.202839 | 0.367553 | 3.13E-04 |
|  |  | EAS | 37 | 1.066259 | 1.008896 | 1.126883 | 0.02297 | 3.13E-04 |
|  |  | EUR | 112 | 1.058457 | 0.816939 | 1.371375 | 0.667251 | 3.13E-04 |
|  |  | HISP | 14 | 1.28622 | 0.892461 | 1.853706 | 0.177061 | 3.13E-04 |
|  |  | SAS | 35 | 1.027912 | 0.989067 | 1.068283 | 0.16131 | 3.13E-04 |
|  |  | TA | 34 | 1.000049 | 0.999881 | 1.000218 | 0.567408 | 3.13E-04 |
|  |  | Meta |  | 1.0001 | 0.9999 | 1.0002 | 0.5572 | 3.13E-04 |
| HbA1c | FN-BMD | AA | 17 | 1.009992 | 0.957065 | 1.065845 | 0.717332 | 3.13E-04 |
|  |  | EAS | 38 | 0.997746 | 0.971214 | 1.025002 | 0.869634 | 3.13E-04 |
|  |  | EUR | 93 | 1.022489 | 0.877002 | 1.192111 | 0.776409 | 3.13E-04 |
|  |  | HISP | 14 | 1.035276 | 0.863483 | 1.241247 | 0.708045 | 3.13E-04 |
|  |  | SAS | 36 | 1.006308 | 0.985562 | 1.027491 | 0.554081 | 3.13E-04 |
|  |  | TA | 33 | 1.000003 | 0.999921 | 1.000084 | 0.949667 | 3.13E-04 |
|  |  | Meta |  | 1 | 0.9999 | 1.0001 | 0.9475 | 3.13E-04 |
| HbA1c | LS-BMD | AA | 17 | 0.998726 | 0.924632 | 1.078757 | 0.974145 | 3.13E-04 |
|  |  | EAS | 38 | 0.991049 | 0.955751 | 1.027652 | 0.627035 | 3.13E-04 |
|  |  | EUR | 94 | 0.982786 | 0.831186 | 1.162037 | 0.839028 | 3.13E-04 |
|  |  | HISP | 14 | 1.021076 | 0.830439 | 1.255476 | 0.843193 | 3.13E-04 |
|  |  | SAS | 36 | 0.989257 | 0.966749 | 1.012288 | 0.357619 | 3.13E-04 |
|  |  | TA | 33 | 0.999969 | 0.999883 | 1.000054 | 0.473819 | 3.13E-04 |
|  |  | Meta |  | 1 | 0.9999 | 1.0001 | 0.471 | 3.13E-04 |
| HbA1c | eBMD | AA | 11 | 1.008852 | 0.967062 | 1.052448 | 0.683053 | 3.13E-04 |
|  |  | EAS | 39 | 1.000287 | 0.989061 | 1.011639 | 0.960303 | 3.13E-04 |
|  |  | EUR | 104 | 1.029906 | 0.962491 | 1.102044 | 0.393574 | 3.13E-04 |
|  |  | HISP | 15 | 0.981973 | 0.918464 | 1.049873 | 0.593836 | 3.13E-04 |
|  |  | SAS | 75 | 0.997341 | 0.991768 | 1.002946 | 0.351773 | 3.13E-04 |
|  |  | TA | 66 | 0.999992 | 0.999957 | 1.000026 | 0.643775 | 3.13E-04 |
|  |  | Meta |  | 1 | 1 | 1 | 0.6401 | 3.13E-04 |

## 4. Discussion

The most prevalent generalized illness of the skeleton is OP, characterized by decreased bone strength predisposing to an increased risk of fracture^37^. OP is a major global threat to public health because to population aging and changing lifestyles. Exploring potential protective or risk factors is essential considering the best treatment for OP currently^38^. The coexistence between OP and T2D has been investigated in a number of observational studies, but the underlying mechanisms are not well understood^39^. Using genetic IVs from publicly available GWAS datasets for glucose and insulin-related traits and T2D on OP, we conducted a MR analysis for the inference of causality. Our research revealed a genetic propensity to T2D and FI levels were causally correlated with a lower incidence of OP. The genetically determined FG levels, 2hGlu, and HbA1c had nonsignificant effects on the risk of OP.

Even though certain observational studies suggested that the risk of T2D may shift as OP progresses, the causal connection between T2D and OP is not well established^40^. Hip and LS-BMD was 4-5% greater among those diagnosed with T2D (Mexican Americans, Whites, and Blacks) than in normal individuals, according to a meta-analysis involving 35 studies^41^. In individuals with T2D, elevated glucose levels have been found to potentially disrupt osteoclastogenesis and osteoclast activity. Additionally, elevated glucose levels have been linked to delayed scaffolding matrix degradation, which in turn inhibits osteoclast-mediated bone matrix degradation and elevates BMD^42^. Furthermore, Dickkopf-related protein-1(DKK-1), a regulator that prevents osteoblast maturation, is expressed at higher levels in T2D patients and these factors may contribute to an increase in the frequency of immature osteoblasts, achieving a further increase in BMD^43^. In addition, a number of investigations have revealed that T2D patients frequently have an obesity or overweight status which indicated that obesity and T2DM frequently coexist. In order for the skeleton to withstand the increased mechanical loading that obesity demands, the BMD must rise in response^44^. Meanwhile, leptin and lipocalin, which are produced during the obesity process, decrease the amount of globulin and sex hormones, increasing the level of free sex hormones. Peripheral adipose tissue can also encourage the conversion of androgens into estradiol and androstenedione into estrone. Estradiol and estrone can counteract bone resorption, and a specific level of estrogen has a protective impact on bone^45^. Other than that, considering patients taking these anti-diabetic medications have a noticeably higher BMD than those who do not, some studies have highlighted the potential of thiazides and statins as preventive or therapeutic interventions in OP^46,47^. One way that statins, which mostly comprised of the reductase inhibitor 3-hydroxy-3-methylglutaryl coenzyme, can promote bone formation is by enhancing the level of expression of the bone morphogenetic protein-2 gene in bone cells^46^. Our findings are theoretically supported by these related investigations that may illustrate the protective action mechanism and principle between T2D and OP.

Utilizing a MR methodology, we discovered that higher FI levels are connected to higher BMD levels. This result implies that FI may have a preventive effect against the development of OP and validates its involvement in the pathophysiology of OP. There may be a possible mechanism between FI with OP given that insulin has the ability to maintain and prevent the loss of bone matrix content^48–50^. Through its direct effect on bone cell activity and its indirect effect on anabolic hormone production, insulin may have an impact on bone homeostasis. It is still unknown if FI and OP are correlated causally. In teenagers, a cross-sectional study found a positive relationship between FI and BMD^51^. Insulin signaling modulates osteoblasts’ ability to build new bone and osteoclasts’ ability to resorb existing bone. The insulin receptor (IR) is actually expressed on the surface of both cell types. Osteoblast proliferation, survival, and differentiation are all dependent on IR, according to experimental data^52^. Moreover, Fulzele et al observed that an IR decreases the inhibitor of Runx2, a transcription factor that determines osteoblast development, and is necessary for osteoblast cell proliferation, existence, and differentiation^52^. It was also demonstrated that osteocalcin, the most prevalent protein specific to osteoblasts and a key player in bone formation, is induced in response to insulin^52,53^. Huang et al noticed that insulin stimulates osteoblasts, promoting osteogenesis, and it also reduces osteoclast activity by inhibiting the RANKL signaling pathway through a research conducted in vitro^54^. Furthermore, research employing cultured osteoblasts in vitro revealed enhanced proliferation and collagen formation in response to insulin therapy^55^. Additionally, insulin might function in concert with parathyroid hormone(PTH) and insulin-like growth factor 1(IGF-1), both of which have anabolic implications for bone cells^56^. PTH can regulate calcium and phosphorus metabolism, while insulin can enhance the effect of PTH on osteoblasts, make osteoblasts differentiate and mature, increase collagen synthesis, and promote the osteogenic activity of cells^57^. One of the primary components in the insulin signaling system, IGF-1, can stimulate bone resorption as well as formation, while its contribution to the formation is more prominent^58^. These relevant investigations that may have demonstrated the protective action mechanism and principle between FI and OP conceptually corroborate our findings.

There are several advantages to our study. First, to adjust for confounders, a two-sample MR method was employed to determine the causative relationship between T2D and OP risk. Secondly, distinct from recent MR analysis studies, the SNPs utilized for T2D originated from many ethnic groups (AA, EAS, EUR, HISP, SAS, and TA), rather than just the European population, potentially resulting in reduced bias. Thirdly, the large sample size used in the aggregated data MR model enhances test performance in comparison to the small sample model based on data by individually, increasing the accuracy of the estimates. Additionally, to offer useful epidemiological evidence in this field, the results were categorized by skeletal sites (TB-BMD, FA-BMD, FN-BMD, LS-BMD, and eBMD). The current study is subject to some constraints. Firstly, due to the paucity of data on potential confounding variables, such as gender, and age stratification, the correlation between genetics and exposure may be overestimated in our MR studies based on genome-wide association analysis data. Secondly, in comparison to the European populations, the sample size in the other populations was rather small. As a result, compared to Europeans, there were consistently less related variations available for study.

## 5. Conclusion

To sum up, our results support the notion that the risk of OP can be decreased by genetically predicted T2D and high FI levels utilizing two-sample MR. Our study’s results raise speculation regarding the etiology of OP and advocate for more investigation to identify the mechanisms underlying the development of OP-related features.

## Data Availability

All data produced in the present study are available upon reasonable request to the authors

